# Acceptability and Feasibility of a Co-Produced Peer Support Group for Parents of Adult Children at Risk of Toxic Drug Poisoning: A Mixed-Methods Pilot Study

**DOI:** 10.64898/2026.11.27.26369145

**Authors:** Jennifer Hawkins, Saranee Fernando, Amy Salmon, Morgan R. King-Roskamp, Frances Kenny

## Abstract

**Background:** Affected family members of individuals at risk of overdose experience substantial impacts, yet their needs remain under-addressed within addiction responses. Peer support interventions have demonstrated effectiveness across a range of health conditions, but limited evidence exists regarding peer support groups for substance-affected individuals. This study evaluated the feasibility and acceptability of a co-produced peer support group intervention developed for parents of adult children at risk of overdose in British Columbia, Canada.

**Methods:** An external mixed-methods pilot feasibility study was conducted across two community-based non-profit sites. The 12-week intervention was informed by the Stress-Strain-Information-Coping-Support model and consisted of weekly two-hour sessions co-facilitated by a peer parent and professional staff member under clinical supervision. Implementation outcomes were assessed using Proctor et al.’s implementation framework. Quantitative measures included recruitment, retention, attendance, measure completion, participant satisfaction, and facilitator logs. Qualitative data were collected through semi-structured interviews with program participants, facilitators, and clinical supervisors and analyzed using collaborative framework analysis.

**Results:** Twenty-two individuals participated in the study, including 16 program participants, four facilitators, and two clinical supervisors. Recruitment indicators suggested strong intervention uptake, with 88.5% of screened individuals meeting eligibility criteria and expressing interest in participation. Study retention was 94%, program completion was 100%, and overall attendance averaged 77%. Survey completion reached 91.7%, and participants rated the acceptability of study procedures highly. Overall satisfaction with the intervention was 9.1/10, with participants reporting strong feelings of comfort, safety, and relevance. Qualitative findings indicated that shared lived experience, emotional validation, social connection, education, and balanced facilitation contributed to a positive group dynamic. Participants described reduced isolation, increased hope, enhanced coping, and appreciation for the integration of educational content with peer support. Facilitators and clinical supervisors reported high fidelity to the intervention design and viewed implementation within existing community services as feasible and potentially low cost. Suggestions for refinement included enhanced facilitator training, additional information on resources, and strengthened recruitment strategies.

**Conclusions:** This co-produced peer support group intervention demonstrated strong feasibility and acceptability for substance-affected family members. Findings support progression to larger-scale evaluation and contribute to a growing evidence base for peer support approaches addressing the needs of substance-affected families.

**Highlights:**

- A co-produced peer support group for substance-affected parents was highly acceptable.
- Participants valued shared experience, connection, and practical support as well as education.
- Participants reported reduced isolation and enhanced coping skills.
- The pilot demonstrated strong acceptability and feasibility outcomes.

## 1.0 INTRODUCTION

### 1.1 Toxic drugs and affected family members

Within the context of a global contagion of unregulated drugs tainted with synthetic opioid and opioid analogues, the prolonged, multi-sectoral response in British Columbia (BC), Canada has proven efficacious in notable measures such as reductions in mortality and hospitalizations.^1–6^ However, a long-standing base of research extends a call to respond to the needs of individuals and families impacted by a loved one’s substance use. Research indicates that affected family members (AFMs, including “chosen” family) represent a considerable healthcare burden,^7–10^ and individualistic responses to addiction are failing to act on available evidence.^7,11^ AFMs constitute a critical and often overlooked support for people at high risk of overdose who use alone.^12–14^ This is particularly true for those living in semi-urban and rural settings, where services are often sparse,^15–17^ and the increasing toxicity of the supply and difficulties accessing appropriate treatment intensify the excruciating dilemmas and stress faced by family carers.^17,18^ Despite their key role and the intense stress and healthcare burdens born by AFMs, however, efforts to address the crisis have largely ignored their needs.^15,18^ The outcomes of this lack of support include declining health and deteriorating relationships;^7–10,12^ conversely, including supports for AFMs in substance use care enhances positive outcomes.^19–21^ Peer support in particular may offer significant alleviation of acute stress burdens and enhance resilience, buffering against the harms of isolation in relationships.^17,18^

### 1.2 Peer support interventions for affected family members

Numerous systematic reviews and meta-analyses have examined the effectiveness of peer support interventions (PSIs), particularly PSIs addressing mental health, where robust evidence exists for improvement in personal and clinical outcomes.^22–25^ In particular, PSIs have been shown to reduce symptoms of depression^23,26^ and generate strong outcomes related to hope, empowerment, and quality of life.^27^ While most systematic reviews and meta-analyses evaluate the evidence for PSIs in general, several reviews address peer support group (PSG) interventions in particular. In these, PSGs have been shown to result in improvements in empowerment and self-efficacy,^22,28^ recovery,^28,29^ increased social connection and support,^28,30^ improvements in coping, reduced psychological discomfort,^31^ and benefits from peer-delivered education and information.^32^ A minority of reviews suggest there is insufficient evidence for PSGs and that high quality clinical trials of PSGs are needed;^29,30^ however, Price et al.’s recent map of high-quality evidence for PSIs in health and social care suggests a strong evidence base for PSIs, including PSGs, specifically in providing educational and social support, and help with self-care and self-management.^33^

While the evidence for PSIs is robust, and the evidence for PSGs is somewhat mixed but significant, less evidence exists regarding PSIs or PSGs specifically for AFMs of individuals at risk of overdose. However, Worrall et al.’s review of the evidence for PSGs in mental health demonstrated a consistent pattern of evidence, over a long period of time, confirming the effectiveness of PSGs for AFMs.^34^ Additionally, recent studies with substance-affected family members provide self-reported evidence of positive outcomes from PSIs, such as increased self-efficacy and emotional support.^35–37^

### 1.3 Theory-informed peer support groups

Since 2018, our team’s community-based participatory research (CBPR) in the Fraser East region of BC^38^ has studied risk factors contributing to toxic drug poisoning, examining the perspectives of both people who use drugs alone and their loved ones. Our research suggests that the experience of AFMs is aligned with Orford et al.’s stress-strain-information-coping-support (SSICS) model,^17,39,40^ a non-pathological framework based on research conducted in diverse sociocultural contexts that illustrates how stress and strain can erode family members’ health and quality of life.^7,14,41^ The SSICS model proposes that the substance misuse of a loved one is a chronic social and economic stressor, with AFMs experiencing health-related consequences resulting from an interaction between lack of information and social support and dilemmas about how to cope.^14,39^ Interventions based on the SSICS model prioritize the importance of acknowledging the stress and strain family members experience and responding with information and social support; these interventions recognize challenges without assigning blame and without requiring direct participation of the loved one using substances.

During our CBPR research, we encountered Parents Forever (PF), a long-running PSG program that received public health funding for many years but had not been studied or scaled up. The PF program offered ongoing, weekly sessions for parents of adult children in addiction that were facilitated by a paid, clinically-supported peer who had group facilitation training. The structured sessions offered space for emotional support, education, and skill-building. According to the SSICS model, social support that is informational, emotional, behavioural or material can effectively mediate against the cumulative stress burden of AFMs, improving their ability to cope and thus their overall wellbeing.^39^ PF appeared to offer a peer-led model that integrated the components of the SSICS framework and addressed identified needs of AFM in our research.^17,18^ In accordance with the principles of power-sharing embedded in CBPR methodology,^38^ we spent two years working with PF’s founder and program staff, discovering and articulating its basic program architecture and evaluating program determinants to develop an initial program theory guiding implementation.^42,43^

This paper presents results of a mixed-methods external pilot feasibility study^44,45^ that assessed the intervention and research methods using metrics mapped onto Proctor et al.’s taxonomy of implementation outcomes.^46,47^ Our results contribute to an emerging body of evidence on peer support interventions for substance-affected individuals and families.

## 2.0 METHODS

### 2.1 Co-production of a peer support group model

This study was embedded within a multi-year CBPR project that prioritized reciprocity and power sharing, core elements of CBPR emphasized by prominent theorists and practitioners.^38,48,49^ As the project transitioned to focus on intervention development, we employed a CBPR-aligned co-production approach, which can also improve feasibility and acceptability by amplifying trust and reciprocity.^50–54^ While PF had been running for more than 20 years, despite considerable commendations by clinicians, it had not been fully articulated in terms of its philosophy or program architecture, nor had it been studied or scaled up. No analysis of contextual enablers had been conducted, and the program did not have reproduceable materials to support replication. Thus, the project held strong appeal and benefits for all partners.

To begin, we spent several months listening to stories about the history of PF and engaging with its program founder and current staff to articulate foundational values and key methods. We then conducted an evaluation exploring contextual determinants and self-reported outcomes, developing an initial program theory.^42,55^ We then co-produced an updated website with the PF founder that included input from PF participants, as well as a training toolkit that incorporated contexts and mechanisms. Concurrently to our work with PF, two researchers on our team met monthly for over 12 months with a group of four treatment naïve AFMs. They were paid as peer consultants and provided input on our prior findings, the components of the SSICS model, and the intervention; their perspectives contributed validation and additional insight to our approach.

The intervention was administered under clinical supervision as a weekly, two hour group session co-facilitated by a professional and a substance-affected parent (peer) across two sites over 12 weeks. Sessions contained structured time for education, mutual support and practical skill-building through educational presentations, sharing stories and collaborative problem-solving. All co-facilitators and clinical supervisors received training prior to intervention initiation. Supplementary Figure 1 outlines the initial program theory that guided implementation. Supplementary Table 1 presents an annotated session agenda linking content to theory. Supplementary Table 2 depicts session ground rules.

### 2.2 Implementation framework

In Table 1, we map our outcomes onto Proctor et al.’s taxonomy of implementation outcomes;^46^ however, we acknowledge that the constructs are not always harmonized in the literature and can be conceptually interrelated and overlapping.^47^ The table provides additional clarification on our definitions, analysis, and data collection.^56^ We note that we explored appropriateness and feasibility of the intervention in a prior research phase, where we employed extensive stakeholder consultation^55^ and evaluation methods to understand barriers and facilitators.^38,42^ We also note that preliminary cost assessment was conducted qualitatively with program operators.

**Table 1.**
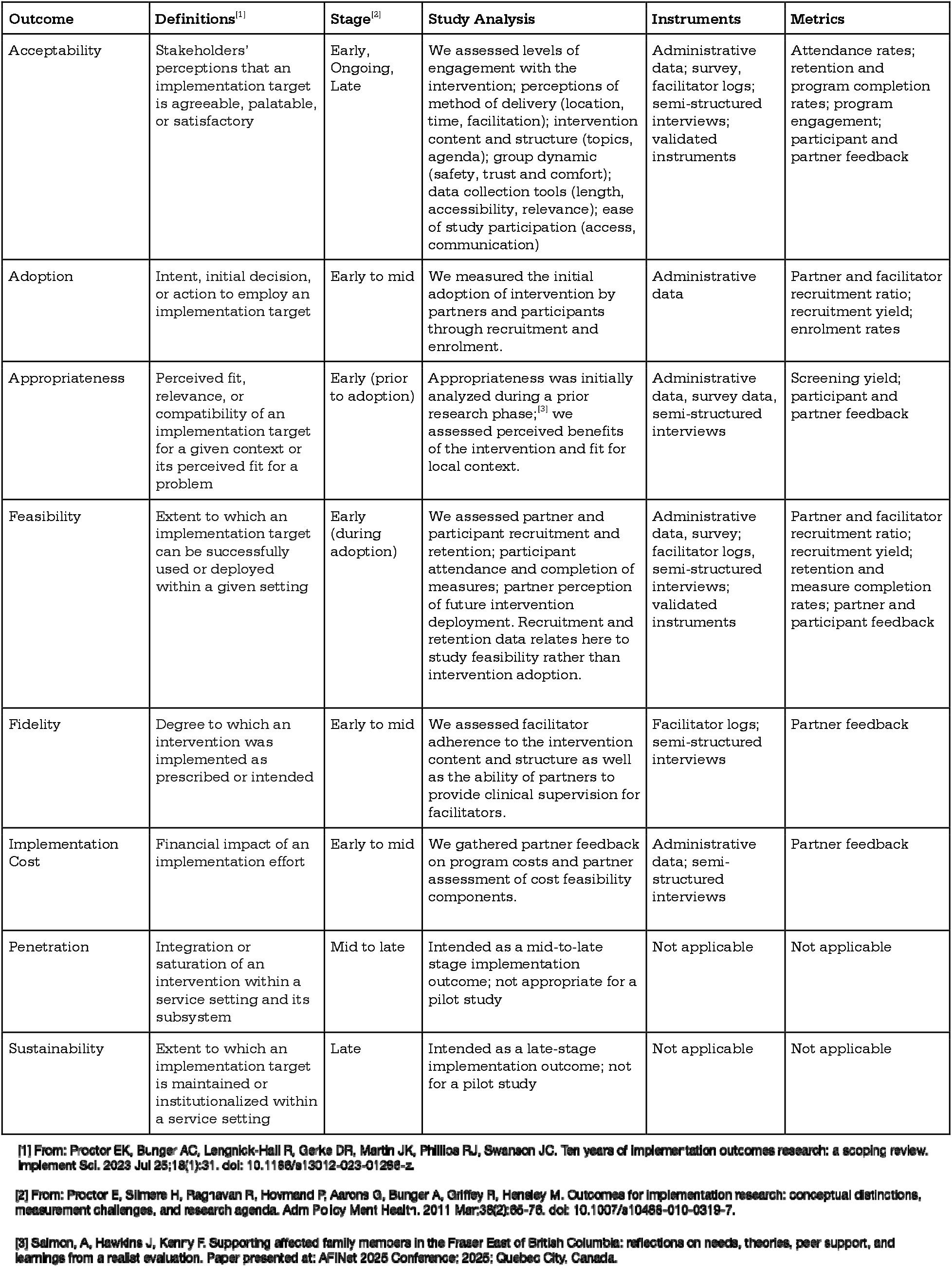
Taxonomy of implementation outcomes.

| **Outcome** | **Definitions**<sup>[1]</sup> | **Stage**<sup>[2]</sup> | **Study Analysis** | **Instruments** | **Metrics** |
|---|---|---|---|---|---|
| Acceptability | Stakeholders’ perceptions that an implementation target is agreeable, palatable, or satisfactory | Early, Ongoing, Late | We assessed levels of engagement with the intervention; perceptions of method of delivery (location, time, facilitation); intervention content and structure (topics, agenda); group dynamic (safety, trust and comfort); data collection tools (length, accessibility, relevance); ease of study participation (access, communication) | Administrative data; survey, facilitator logs; semi-structured interviews; validated instruments | Attendance rates; retention and program completion rates; program engagement; participant and partner feedback |
| Adoption | Intent, initial decision, or action to employ an implementation target | Early to mid | We measured the initial adoption of intervention by partners and participants through recruitment and enrolment. | Administrative data | Partner and facilitator recruitment ratio; recruitment yield; enrolment rates |
| Appropriateness | Perceived fit, relevance, or compatibility of an implementation target for a given context or its perceived fit for a problem | Early (prior to adoption) | Appropriateness was initially analyzed during a prior research phase;<sup>[3]</sup> we assessed perceived benefits of the intervention and fit for local context. | Administrative data, survey data, semi-structured interviews | Screening yield; participant and partner feedback |
| Feasibility | Extent to which an implementation target can be successfully used or deployed within a given setting | Early (during adoption) | We assessed partner and participant recruitment and retention; participant attendance and completion of measures; partner perception of future intervention deployment. Recruitment and retention data relates here to study feasibility rather than intervention adoption. | Administrative data, survey; facilitator logs, semi-structured interviews; validated instruments | Partner and facilitator recruitment ratio; recruitment yield; retention and measure completion rates; partner and participant feedback |
| Fidelity | Degree to which an intervention was implemented as prescribed or intended | Early to mid | We assessed facilitator adherence to the intervention content and structure as well as the ability of partners to provide clinical supervision for facilitators. | Facilitator logs; semi-structured interviews | Partner feedback |
| Implementation Cost | Financial impact of an implementation effort | Early to mid | We gathered partner feedback on program costs and partner assessment of cost feasibility components. | Administrative data; semi-structured interviews | Partner feedback |
| Penetration | Integration or saturation of an intervention within a service setting and its subsystem | Mid to late | Intended as a mid-to-late stage implementation outcome; not appropriate for a pilot study | Not applicable | Not applicable |
| Sustainability | Extent to which an implementation target is maintained or institutionalized within a service setting | Late | Intended as a late-stage implementation outcome; not for a pilot study | Not applicable | Not applicable |

[1] From: Proctor EK, Bunger AC, Lengnick-Hall R, Gerke DR, Martin JK, Phillips RJ, Swanson JC. Ten years of implementation outcomes research: a scoping review. Implement Sci. 2023 Jul 25;18(1):31. doi: 10.1186/s13012-023-01286-z.
[2] From: Proctor E, Silmere H, Raghavan R, Hovmand P, Aarons G, Bunger A, Griffey R, Hensley M. Outcomes for implementation research: conceptual distinctions, measurement challenges, and research agenda. Adm Policy Ment Health. 2011 Mar;38(2):65-76. doi: 10.1007/s10488-010-0319-7.
[3] Salmon, A, Hawkins J, Kenny F. Supporting affected family members in the Fraser East of British Columbia: reflections on needs, theories, peer support, and learnings from a realist evaluation. Paper presented at: AFINet 2025 Conference; 2025; Quebec City, Canada.

### 2.3 Recruitment and Data Collection

Non-profit partners, clinical supervisors and co-facilitators were selected and recruited through existing relationships from our prior CBPR work in community. We recruited program participants through purposive-convenience sampling, targeting community service networks and geographical areas through digital and physical posters. Program participants identified as a parent of an adult child 19+ at risk of a toxic drug poisoning. We employed a mix of quantitative and qualitative tools, including administrative data, surveys, validated instruments, facilitator logs, and semi-structured interviews administered at various timepoints across the study.

Table 1 above links instruments and metrics to outcomes, and Table 2 provides details regarding participant type, data, and timepoints. Validated instruments included the following: Warwick-Edinburgh Mental Wellbeing Scale (WEMWBS);^57^ EuroQol 5 Dimensions Scale (EQ-5D-5L);^58^ Zarit Burden Interview 22-item scale;^59^ General Self-Efficacy Scale 10-item version;^60^ Perceived Social Support: Medical Outcomes Study Social Support Survey;^61^ Supplementary Table 3 provides additional information. Our use of validated instruments measured the acceptability and feasibility of these tools via measure completion and participant feedback, as our pilot was not powered for statistical significance in testing efficacy.^62^

**Table 2.** Participants, data and timepoints.

| **Participant Type** | **Instrument** | **Data collected** | **Timepoint** |
|---|---|---|---|
| **Family Members** | Demographic Questionnaire | Age, gender, ethnicity, employment status, income level, psychosocial support service access (y/n), years of loved one’s addiction | T0 |
|  | Validated Instruments | Mental wellbeing (WEMWBS ); quality of life (EQ-5D-5L ); caregiver burden (Zarit Burden Interview); self-efficacy (GSES); perceived social support (MOS SSS) | T1, T2, T3 |
|  | Participant Survey | Satisfaction re: method of delivery, content and structure, group dynamic, validated instruments, willingness to continue intervention | T2 |
|  | Semi-structured Interview | Qualitative perspectives on method of delivery (location, time, facilitation); intervention content and structure (topics, agenda); group dynamic (safety, trust and comfort); strength or weakness of perceived support; perceived impact; data collection tools (length, accessibility, relevance); ease of study participation (access, communication) | T2 |
| **Facilitators** | Facilitator Logs | Attendance data; agenda adherence; ground rule violations; levels of engagement (number of participants sharing personal perspectives or experiences); topics covered during discussion or presentations | TW |
|  | Semi-structured Interview | Qualitative perspectives on barriers and facilitators to adherence to program requirements; skill-building resources; appropriateness and effectiveness of program approaches; preparation, training and support; implementation feasibility; experiences with methods of delivery, content and structure, group dynamic; participant engagement with concepts and content; overall efficacy | T2 |
| **Supervisors** | Semi-structured Interview | Qualitative perspectives on experience as an organization partner and clinical supervisor; readiness of facilitators; barriers and facilitators to implementation; recommended changes; cost feasibility; overall impression of acceptability and feasibility of program and implementation | T2 |

Legend
T0 - enrolment
T1 - pre (prior to week 1)
T2 - post (12 weeks)
T3 - follow-up (3 months post)
TW - weekly during 12-week intervention phase

Semi-structured interviews explored qualitative aspects of the research methods and intervention acceptability, feasibility, appropriateness and fidelity. Most questions focused on the intervention, probing method of delivery, content and structure, and group dynamic. Supervisor and facilitator interviews included additional questions regarding appropriateness, fidelity and cost.

### 2.4 Data Analysis

Quantitative data on implementation outcomes were analyzed descriptively. Statistical analysis was conducted using IBM SSPS Statistics, and survey measures are presented as counts, proportions, and percentages, with standard deviations (SDs) and 95% confidence intervals (95% CIs) included when applicable. Confidence intervals were calculated using the Clopper-Pearson method.^63^

For the semi-structured interview data, three qualitative coders (J.H., S.F., M.K.R.) conducted a collaborative framework analysis^64^ conducive for participatory work.^65^ After data familiarization, coding was performed both deductively and inductively, guided by the study objectives with room for new codes to emerge through open coding. Each researcher coded independently, and definitions were discussed and iteratively refined throughout the analysis to ensure accuracy. Researchers then independently created analytic frameworks for participant and facilitator data, respectively, conducting five analytic meetings to discuss interpretations and reach consensus on the application of codes as well as resolve disagreements relating to codebook definitions. The codebook was subsequently reviewed and consolidated into a shared framework matrix. Coders then performed indexing^64^ and examined codes and categories for conceptual overlap, collapsing and merging content to promote consistency and coherence. The master framework matrices incorporated final definitions and included data summaries beneath each column of the matrix. Representative quotations were then selected to illustrate key themes and provide contextual support.

The study was approved by the University of British Columbia Providence Health Care Research Ethics Board (H25-00829). All participants gave informed consent in writing.

## 3.0 RESULTS

### 3.1 Participants

We recruited a total of 22 participants across two non-profit sites, including two clinical supervisors (one per site), four co-facilitators (one staff and one peer per site), and 16 program participants. Table 3 presents demographics of program participants. Most participants reported that their adult child had been in addiction for more than 10 years. The majority of program participants were female, which is consistent for research with AFMs,^14,15,39^ and more than 50 years old, which reflects eligibility requirements for parents of adult children. Program participants differed in levels of income and employment status. However, our prior exploration of contextual determinants^42^ indicated that demographic differences were less important to implementation outcomes than the specificity of shared experiences; this is further confirmed in the qualitative findings discussed below.

**Table 3.** Program participant demographics.

| **ITEM**<sup>[a]</sup> | **n** | **%** |
|---|---|---|
| **Age** |  |  |
| 30-39 | 1 | 7.7 |
| 40-49 | 1 | 7.7 |
| 50-59 | 3 | 23.1 |
| 60-69 | 5 | 38.5 |
| 70-99 | 5 | 23.1 |
| **Gender** |  |  |
| Male | 2 | 15.4 |
| Female | 11 | 84.5 |
| **Ethno-Racial Identity** |  |  |
| White | 8 | 61.5 |
| Indigenous | 2 | 15.4 |
| More than one of the above | 2 | 15.4 |
| Choose not to disclose | 1 | 7.7 |
| **Service Access (for self)** |  |  |
| Accessing Services | 2 | 15.4 |
| Not accessing services | 11 | 94.5 |
| **Employment Status** |  |  |
| Employed | 7 |  |
| Unemployed | 6 |  |
| **Income of Employed (n=7)** |  |  |
| Less than \$35,000 | 1 | 13.3 |
| \$35,000-\$60,000 | 3 | 42.9 |
| \$91,000-\$135,000 | 3 | 42.9 |

[a] Items with zero responses are not included.

### 3.2 Initial engagement and recruitment

Earlier stages of partner engagement indicated that the intervention was appropriate for the study setting and likely to produce sufficient uptake.^42^ Recruiting community partners, clinical supervisors, and co-facilitators reflected this initial assessment, with respective recruitment ratios of 1:1, 1:1 and 1:1.5 indicating satisfactory probability of adoption and partner recruitment feasibility.

Figure 1 presents program participant recruitment flow and retention metrics. Of the 26 individuals screened, 88.5% met inclusion criteria and expressed a desire to participate. The study enrolment rate of 69.6% reflects scheduling conflicts or cohort caps. Groups required a minimum of five and a maximum capacity of 10 participants. Site A reached 110% upper capacity limit with an additional waitlist of 50% of upper capacity limit, and site B reached 50% of upper capacity limit (100% of lower capacity limit). Given the recruitment yield of 80% in addition to the proven ability of the intervention for online delivery, recruitment and enrolment data indicate strong probability of intervention adoption and initial study feasibility.

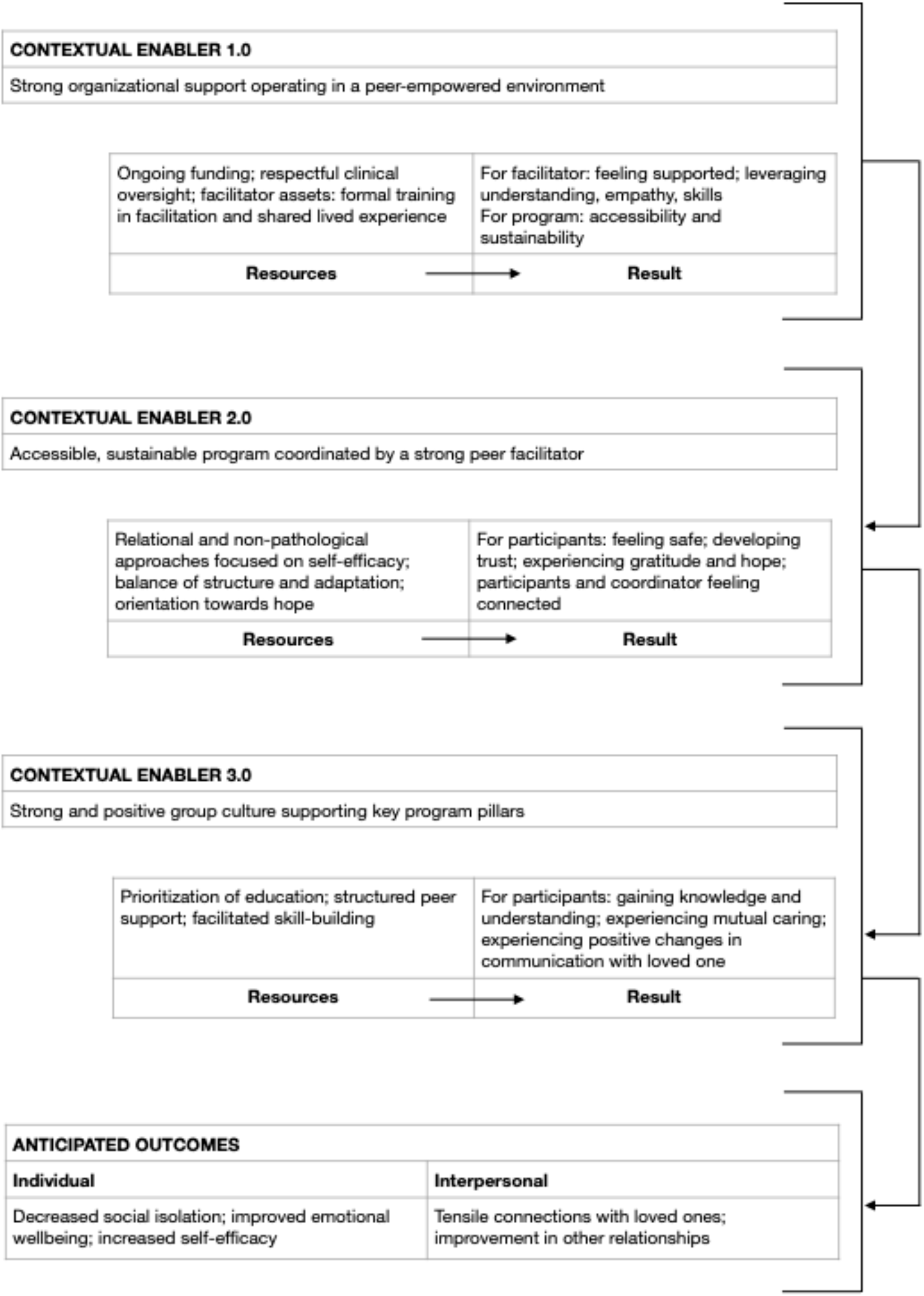

**Figure 1.**
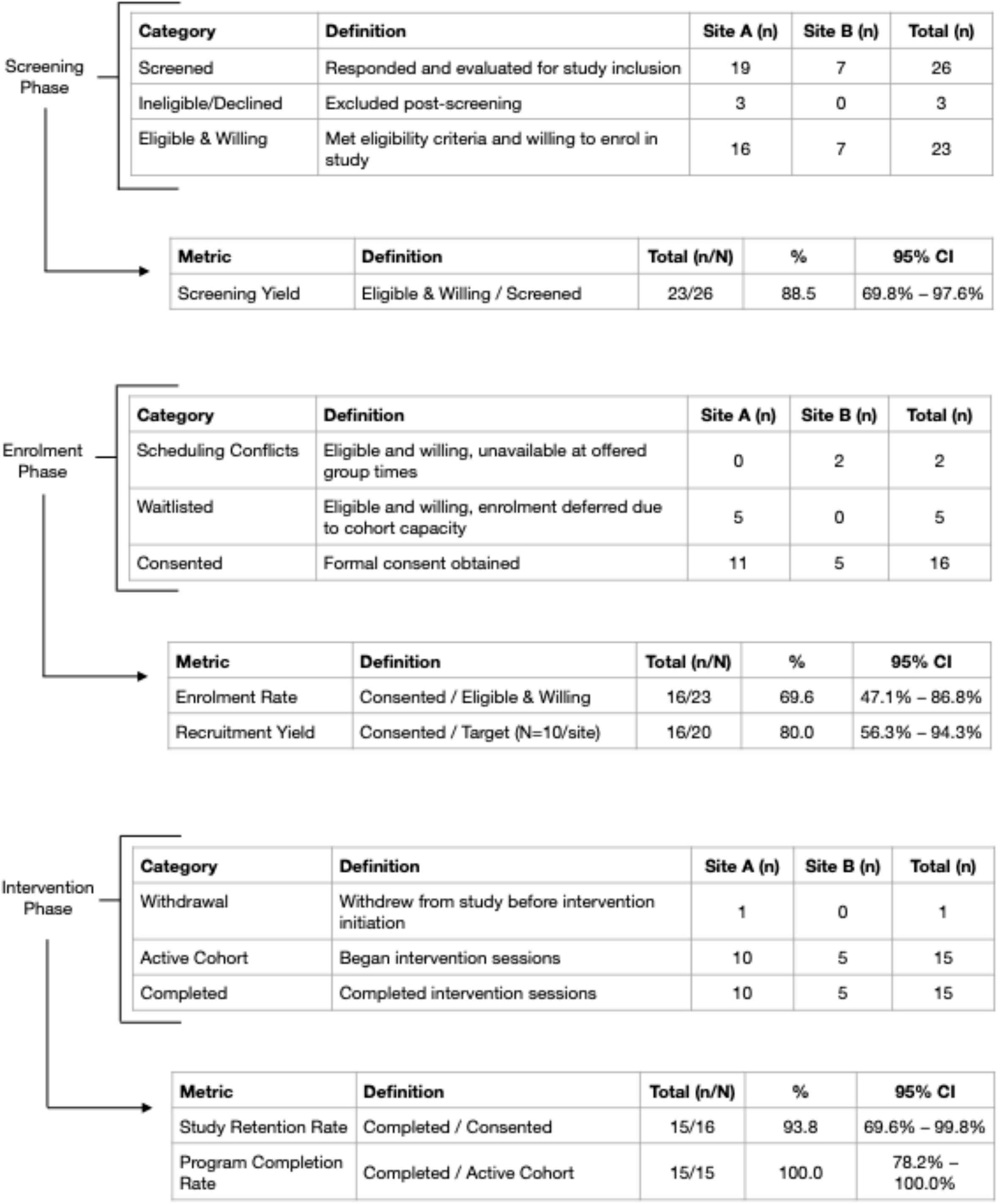
Participant flow and retention.

### 3.3 Intervention implementation

A total of 16 program participants provided informed consent. One participant withdrew prior to the start of the sessions due to a change in employment; thus, the study retention rate was 94% and the actual program completion rate was 100%. A significant indicator of acceptability is that once participants experienced the intervention, none of them dropped out; furthermore, although the sessions were held during the summer during typical vacation times, facilitator logs reported that the overall attendance rate was 77%. Supplementary Table 4 presents detailed attendance rates across sites and participants. While one record was missing, facilitator interview data also affirmed consistently high levels of attendance.

Facilitator logs also recorded very high levels of engagement with the intervention, with almost every participant sharing perspectives or experiences at all sessions. Facilitator logs also recorded close adherence to the ground rules, and facilitator logs and interview data reported that the program agenda was easily followed with few deviations, indicating fidelity to the intervention approach and structure. Consistent with our prior assessment of appropriateness, topics addressing communication, boundaries, self-care and resources were reported as particularly salient. Overall, facilitator logs provided a strong indicator of program acceptability and the feasibility and fidelity of program delivery.

Program participants also affirmed the acceptability and feasibility of methods. The stipend structure, which coincided with data collection time points, offered an effective procedural mechanism for measure completion rates (see Table 4). High completion rates across all data collection points indicate low participant burden, with an overall completion rate of 91.7%. Despite completing 71 validated items at three different time points, participants rated the length, time and relevance of these instruments highly, with an overall satisfaction rate of 4.9/5.0 (see Supplementary Table 5). Item completion rates are not presented, as they were fixed at 100% via digital survey configuration settings; however, high overall completion rates demonstrate that forced-response did not induce participant fatigue.

**Table 4.** Measure completion rates.

| **Participant Type** | **Instrument** | **Completed** | **Expected** | **Rate (%)** | **95% CI** |
|---|---|---|---|---|---|
| **Family Members (n=16/15)**<sup>[a]</sup> | Demographic Questionnaire | 14 | 16 | 87.5% | [61.7%, 98.5%] |
|  | Validated Instruments<br>(Pre) | 14 | 16 | 87.5% | [61.7%, 98.5%] |
|  | Validated Instruments<br>(Post) | 15 | 15 | 100% | [78.2%,100%] |
|  | Validated Instruments<br>(3 month follow up) | 15 | 15 | 100% | [78.2%,100%] |
|  | Participant Survey | 14 | 15 | 93.3% | [68.1%,99.8%] |
|  | Semi-structured Interview | 14 | 15 | 93.3% | [68.1%,99.8%] |
| **Facilitators<br>(n=4)** | Semi-structured Interview | 4 | 4 | 100% | [39.8%,100%] |
|  | Facilitator Logs<sup>[b]</sup> | 18 | 24 | 75% | [53.3%, 90.2%] |
| **Supervisors<br>(n=2)** | Semi-structured Interview | 2 | 2 | 100% | [15.8%, 100%] |
| **TOTAL** |  | **110** | **120** | **91.67%** | **[85.2%, 95.9%]** |

[a] Number adjusted based on active cohort.
[b] Only one facilitator log per session was required; both co-facilitators filled out the log for 4 sessions. Additional data not imputed in total calculations.

### 3.4 Intervention feedback

Participants were also asked to rate their level of satisfaction with the content, structure, delivery method and group dynamic of the sessions, as well as their willingness to continue. Every indicator was rated highly, with an overall satisfaction score of 9.1/10.0. Participants particularly rated their sense of comfort and safety highly, as well as the intervention structure, relevance, and perceived impact. Supplementary Table 6 presents item-level results. The majority of participants (78.6%) indicated that they desired to continue attending the PSG, with the remaining two out of three participants describing transportation or location as prohibitive issues rather than the intervention.

#### 3.4.1 Qualitative data on content and structure

> *“I find so much value in hearing stories and hearing other people’s experiences.”* – Nancy

Our analysis assessed the acceptability and appropriateness of the program’s content and structure. Participants reported that content, including pre-selected topics and peers sharing their own experiences, was perceived as relevant and helpful, even when several topics reinforced existing knowledge. According to participant accounts, learning was strongest when combined with peer discussion, although some participants and facilitators desired more concrete, up-to-date information on local resources for additional relevant support. Overall, participants reported learning the most through hearing others’ experiences, which provided strategies, new perspectives, and emotional support through a sense of validation. At times, however, perceived usefulness varied depending on group dynamics, such as when discussions became unevenly focused on a single story.

Facilitators and clinical supervisors reported a high level of fidelity in implementing the sessions as intended while also expressing a need for additional support selecting educational topics. Facilitators and participants generally felt that the structure of the sessions, including the agenda and length of time, were appropriate and effective in creating routine and flow. However, some participants’ busy lives and occasional absences affected the sense of engagement. While most felt the duration of the sessions was sufficient, others noted that time constraints and uneven sharing sometimes limited deeper discussion, suggesting a need for better balance or longer duration of the sessions or of the program. Some also mentioned the need for additional time for absorbing and integrating the material and discussions.

#### 3.4.2 Qualitative data on delivery method

> “*It was well organized enough that you kind of felt comfortable and kind of knowing what was coming each week, but not rigid enough that people couldn’t, it couldn’t sort of go wherever it needed to go. So, there was enough structure, but it wasn’t inflexible. So, I thought it was a really nice balance.”* – Kate

Facilitators were generally perceived as skilled, knowledgeable, and effective in creating an appropriate environment for participants. While minor concerns emerged around clarity of purpose or occasional moments of going off track, facilitators appeared largely able to guide discussions, maintain balance, and foster a safe, engaging group dynamic. Program participants stressed that balancing the sessions through providing sufficient structure while also ensuring flexibility for sharing was an especially valued skill.

The mode of co-facilitation demonstrated acceptability, as the shared delivery between a peer and professional staff was well-received by program participants, who tended to more closely identify with either one or the other. Participants particularly valued facilitators with lived experience, noting they added authenticity, relatability, and a stronger sense of connection. Several participants noted that when facilitators did not have lived experience, they were able to draw from their expertise and other life experiences.

Facilitators expressed ease in co-facilitation, reporting only a few, easily-resolved issues that were mitigated by clinical supervision and prior training. They expressed that the PF training was helpful in establishing role delineation and relatability between co-facilitators; however, peer facilitators reported that their relationship with the clinical supervisor and the necessity for filling out facilitator logs was sometimes unclear. Overall, the facilitators’ positive response and facility in working together affirmed the general acceptability, feasibility and fidelity in implementing a co-facilitation model.

#### 3.4.3 Qualitative data on group dynamic

> *“Like I said, when I told my story about my son, everybody was really, really understanding. They weren’t looking at me like, ‘Well, just tell him to stop.’ We hear that a lot. ‘Just tell them to smarten up.’ It doesn’t work. And I realized that, yeah, everybody was supportive and they didn’t judge that I had an addicted child.”* – Terri

Emotional safety, trust and comfort were reported as securely established during group sessions. Participants related exceedingly satisfactory sentiments regarding a strong sense of connection and belonging through shared experiences, which ultimately helped normalize their struggles and reduce feelings of isolation. Meeting peers who overcame challenging circumstances also provided participants with a concrete sense of hope. Notably, participants described developing close, family-like connections which further fostered a strong sense of belonging and mutual understanding. These relationships deepened over time, although occasional tensions or differences in views were present.

Participants described increased comfort developing through a caring and supportive environment where they could share at their own pace and feel understood. This sense of comfort was reinforced by mutual support and shared experiences, allowing participants to become more open over time in a group setting. Growing trust and close connections were also noted by facilitators, who expressed that the underlying approaches depicted in the ground rules were important and helped establish the positive group dynamic.

#### 3.4.4 Qualitative data on methods

> *“Oh, the survey was really confusing for me. Because of the way they were asking the questions, I wasn’t sure if they were asking me how it was towards my relationship with my addict or my relationship with myself.”* – Jackie

Participants noted a need for clearer communication about session logistics, facilitator contact information, and guidelines (such as advice-giving compared with story-sharing). While survey data indicated the acceptability of the validated instruments, qualitative feedback offered more nuance. Many participants found the surveys to be simple and easy to complete, while others reported confusion about whether questions referred to themselves or their loved ones, as well as challenges depicting changing circumstances and relationship dynamics.

Clinical supervisors expressed their belief that integrating the PSGs into their existing programs and organizational structure would be attainable and desirable, underscoring acceptability and feasibility for broader implementation. Their assessment of cost highlighted the variability between potential operators depending on factors such as space, staff remuneration, and budget line item availability for peer stipends and snacks. Overall, they expressed the belief that the PSG was a low cost intervention, particularly when it fit into existing program structures; however, it was noted that government budgets often change, and non-profit programs and structures adapt to fit changing mandates and grants.

Supplementary Table 7 presents quotes supporting the qualitative themes discussed above. Overall, participants conveyed receiving benefits from the intervention that reflected the SSICS model’s logic of social support (feeling connected, less isolated) and information (learning from peers, increased knowledge) that led to improved coping (sense of empowerment, improved skills).

## 4.0 DISCUSSION

### 4.1 Recommended adaptations

#### 4.1.1 Research methods

We were unable to definitively account for the differences in recruitment numbers between sites. Because our recruitment was passive and more limited in scope, scaling out would require a more comprehensive strategy and enhanced recruitment through health and social service entities. Additionally, a pilot of online groups could accommodate recruitment overflows, as site A exceeded the capacity limit in addition to requiring a waitlist.

While the digital format for data collection was accessible, greater clarity and specificity in introducing the survey questions could improve understanding. However, digital data collection in a larger trial would require enhanced automation, whereas some participants could require more assistance than a digital platform would allow. Because both facilitators and program participants requested improved mechanisms to communicate with each other, enhanced facilitator training on research methods could provide program participants additional support in understanding procedures that automation would be unable to provide.

#### 4.1.2 Intervention

Program participants and facilitators highlighted a need for additional education that would provide real-time information on policies and services for themselves and their loved one, which could be easily integrated through additional facilitator training. The overall feedback affirmed other research suggesting the need to provide both educational resources and social support,^37^ reinforcing the SSICS model’s comprehensive approach. Similarly, some participants expressed appreciation for the lived experience of the peer facilitator, and others stressed the need for professional expertise. All participants expressed satisfaction with the co-facilitation model; however, the feedback further underscored the need for enhanced facilitator training to ensure a more consistent balance between individual voices and the application of educational materials.

Program participant, clinical supervisor and facilitator feedback underscored a tension between community-led programs and government-funded service modalities. While many participants expressed the need for ongoing support, health funding bodies often mandate efficient, time-bound cohorts focused on psycho-educational material rather than ongoing, relationally-oriented social support. Our findings stress the need for further cost-benefit analysis, as PSGs may provide wholistic interventions to an under-serviced population at comparatively low cost. While economic issues in implementation have generally received less research attention,^55^ systematic reviews call for additional cost evaluation of PSIs in particular.^33,66^ Peer support has been shown to produce savings, particularly group-based support;^67^ however, the evidence is mixed depending on the settings and methods.^66^ We therefore recommend embedding pilot cost analysis in future implementation research on PSGs.

### 4.2 Conclusion

Our results suggest that the intervention and research methods were acceptable, appropriate and feasible, achieving fidelity adherence and a preliminary low cost assessment. While qualitative data provided additional nuance to high metrics, participants expressed sufficient levels of satisfaction with the intervention. Overall, our pilot demonstrated that a co-produced, theoretically-informed peer support intervention is ready for larger-scale testing to address an evidence gap in PSIs for substance-affected families.

## Acknowledgements

We would like to acknowledge Dr. Anne Whittaker for her assistance in the evaluation that led to our assessment of contextual determinants; Dr. Annaliese Mackenzie-Beck for her assistance with developing the initial study protocol; Dr. Steve Esau and Dr. Natasha Panina-Beardsley for clinical supervision, and Esthie Misner, Connie Long, Heidi Blundell and Lisa Weih for their skilled session facilitation.

## Author contributions

Conceptualization: AS, JH, SF, FK

Methodology: AS, JH, SF, FK

Investigation: JH, SF, MKR, FK

Analysis: JH, SF, MKR, FK

Project Administration: JH

Supervision: AS

Writing – Original Draft: JH, SF

Writing – Review & Editing: All authors

## Statements and declarations

### Ethical considerations

The study was approved by the University of British Columbia Providence Health Care Research Ethics Board (H25-00829) on May 7, 2025. All participants provided written informed consent prior to enrolment in the study. This research was conducted ethically in accordance with the World Medical Association Declaration of Helsinki.

### Consent to participate

All participants provided written informed consent prior to enrolment in the study.

### Consent for publication

Not applicable. Names attached to qualitative quotes are pseudonyms.

### Data availability

Data was collected and managed in concordance with the University of British Columbia Research and Providence Health Care Ethics Boards, which do not permit access to this data. Requests to access data for secondary analysis may be submitted to the corresponding author upon reasonable request.

### Declaration of conflicting interest

The authors have no competing interests to declare.

### Statement on use of generative AI

Generative AI was not used in designing or conducting the research, analyzing data, interpreting findings, or writing the manuscript; it was used to assist with organizing and consolidating supplementary materials, tables, and figures, and to calculate 95% confidence intervals. Draft article highlights and an abstract were generated using Microsoft Copilot (University of British Columbia licensed version) and were subsequently reviewed and revised by the authors.

### Funding

This work was supported by the Canadian Institute of Health Research under the Project Grant F22-01474.

## Notes

### Competing Interest Statement

The authors have declared no competing interest.

