## Supplemental Tables for "Acceptability and Feasibility of a Co-Produced Peer Support Group for Parents of Adult Children at Risk of Toxic Drug Poisoning: A Mixed-Methods Pilot Study": Supplementary tables_MedRxiv.docx

| **Agenda item** | **Description** | **Theory and approach** |
| --- | --- | --- |
| Meeting opening  (5-10 min) | Welcome; review of confidentiality protocol and ground rules; opening statement of intentionality (optional) | Ground rules were based on contextual determinants uncovered during evaluation.^42^ (see Table S2) |
| Sharing and support  (50-60 min) | Check-ins (brief, current, optional updates on self and circumstances); situation-specific support (issues or concerns for detailed group discussion, sharing personal experiences and perspectives); successes (sharing positive stories or learnings) | The three program pillars (social/emotional support, education and skill-building) were based on the Stress-Strain-Information-Coping-Support model ^7,14^  Including positive stories and successes was based on the concept of building “reasonable hope” (Weingarten K. Reasonable hope: construct, clinical applications, and supports. *Fam Process*. 2010;49(1):5-25. doi:10.1111/j.1545-5300.2010.01305.x)  Skill-building and educational content also incorporated peer-developed materials on communication and boundary-setting from prior PF participants (vetted by clinical supervisors). |
| Break  (5 min) | Mental and physical break, includes time for personal connection |  |
| Education and resources (40-50 min) | Presentation and discussion of topics arising from identified needs, decided in advance and approved by clinical supervisors (includes bringing in external experts where appropriate); providing information on relevant resources and services addressing group needs; incorporates practical skill-building (e.g. communication, boundaries, Naloxone training) |  |
| Meeting closing  (5 min) | Moment of reflection and grounding (can be mindfulness moment, statement of intention, etc.) | The closing employed the belief of the need for support “in their own right,” unattached to loved one’s receipt of services or support.^7^ |

Supplementary Table 1. Annotated session agenda

Supplementary Table 2. Peer support group session ground rules

| **Approach** | **Definition** | **Rule** |
| --- | --- | --- |
| Peer-empowered | We value the contributions of other group members in sharing their experiences, and we affirm the wealth of collective wisdom. At the same time, we know that we cannot tell other people what they should do in their unique circumstances. | We commit to withholding advice-giving (“should-ing” each other). |
| Non-pathological | We acknowledge that people can have very different understandings of and experiences with substance use and addiction. Even when we disagree, we fully affirm that parents deserve support “in their own right,” not connected with services addressing their loved one’s use. | We commit to taking a non-judgemental approach. |
| Structured | We understand that topics can be complex and difficult to navigate in a group setting. While we will fully explore issues relevant to the group, we need to provide space for everyone. This might mean that the facilitator must “move things along” from time to time. | We commit to allowing structure to our meetings. |
| Relational | We affirm that we participate in a group where personal interactions are valued and encouraged to the extent where they are possible or desired. This means that we are not in the room with our roles first (e.g., “expert” or “service recipient”) or as passive individuals receiving professional advice or therapy. | We commit to being open to encountering each other as humans first. |
| Hopeful | We understand that our circumstances can be heavy, painful and complex. However, we also affirm that hope is possible. This does not mean ignoring challenges or assuming we can fix everything, but it does mean cultivating reasonable hope in our own lives. | We commit to holding space for positive possibilities. |

Supplementary Table 3. Validated instruments

| **Outcome** | **Instrument** | **Information** |
| --- | --- | --- |
| Functional and emotional wellbeing | Warwick-Edinburgh Mental Wellbeing Scale (WEMWBS) | 14 items; positively worded statements that participants rank on a 5-point Likert scale from “none of the time” (1) to “all of the time” (5). |
| Health-related quality of life | EuroQol 5 Dimensions Scale (EQ-5D-5L) | 6 items; descriptive system measuring five dimensions: mobility, self-care, usual activities, pain/discomfort and anxiety/depression; scored on a 5-point Likert scale; includes visual analogue scale (VAS) depicting self-rated health score. |
| Caregiver burden | Zarit Burden Interview (ZBI) | 22-item version; participants rank statements about caregiver burden on a 5-point Likert scale. |
| Global self-efficacy | General Self-Efficacy Scale (GSES) | 10-item version; measures coping with everyday challenges and adapting to stressful life events; items scored from one to four. |
| Social support | Medical Outcomes Study Social Support Survey (MOS SSS) | 19 items; measures perceived social support in emotional support/informational support, tangible support, positive social interaction and affectionate support. |

Supplementary Table 4. Attendance rates across sites

| **Site & Participant** | **Sessions Attended** | **Sessions Available**^[a]^ | **Rate (%)** |
| --- | --- | --- | --- |
| A-01 | 11 | 12 | 91.7 |
| A-02 | 9 | 12 | 75.0 |
| A-03 | 8 | 12 | 66.7 |
| A-04 | 9 | 12 | 75.0 |
| A-05 | 8 | 12 | 66.7 |
| A-06 | 8 | 12 | 66.7 |
| A-07 | 10 | 12 | 83.3 |
| A-08 | 11 | 12 | 91.7 |
| A-09 | 8 | 12 | 66.7 |
| A-10 | 7 | 12 | 58.3 |
| B-01 | 8 | 11 | 72.7 |
| B-02 | 10 | 11 | 90.9 |
| B-03 | 9 | 11 | 81.8 |
| B-04 | 9 | 11 | 81.8 |
| B-05 | 10 | 11 | 90.9 |
| **TOTAL** | **135** | **175** | **77.1** |

[a] Missing data from site B not imputed

Supplementary Table 5. Participant satisfaction responses on validated instruments

| **Survey Item^[a]^** | **n** | **Mean** | **SD** |
| --- | --- | --- | --- |
| Length of time the items took to fill out | 14 | 5.0 | 0.0 |
| How easy the questions were to understand | 14 | 4.9 | 0.3 |
| How relevant the questions were to your situation | 14 | 4.8 | 0.6 |
| All responses | 14 | 4.9 | 0.2 |

Supplementary Table 6. Program item responses

| **Survey Item** | **n** | **Mean** | **SD** |
| --- | --- | --- | --- |
| How comfortable the facilitators helped attendees to feel | 14 | 9.6 | 0.61 |
| Overall sense of safety in the group | 14 | 9.3 | 0.93 |
| Overall sense of belonging developed in the group | 14 | 9.3 | 0.99 |
| Balance of “moving things along” during the session while also letting people have time to share | 14 | 8.6 | 1.55 |
| How well the facilitator was able to encourage and enable multiple people to share | 14 | 8.9 | 1.61 |
| Personal update portion of the agenda | 13 | 9.4 | 0.96 |
| Problem-solving portion of the agenda | 14 | 9.1 | 0.95 |
| Portion of the agenda devoted to sharing successes | 14 | 9.4 | 0.93 |
| Education portion of the agenda | 14 | 8.9 | 1.41 |
| Order in which the agenda items occurred | 14 | 9.2 | 0.98 |
| Types of topics discussed during the meeting | 14 | 9.0 | 1.30 |
| Overall attitudes displayed by other group members | 14 | 9.1 | 1.14 |
| Proximity of the group to where you live | 14 | 8.6 | 1.95 |
| Physical space of the meeting | 14 | 9.4 | 0.85 |
| Impact of the group on your own wellbeing | 14 | 9.0 | 1.04 |

Supplementary Table 7. Exemplar quotes from qualitative data

| **Categories** | **Participant (n=14) Exemplar Quotes** | **Facilitator (n=6) Exemplar Quotes** |
| --- | --- | --- |
| **Content and Structure** | “Everything we got was helpful, and we got just as much from the materials that we had as we did from each other.” - *Matthew*    “There were also some really lovely times where people very gently both supported somebody who was dealing with something tricky and, without it being advice giving, it was just, I don't know how to explain it, but it was just a really gentle sharing of possible ideas” - *Kate*    “I did like the topics. I think that, I loved the one where we were shown how to use the Narcan kits properly” - *Betty*    “It was really good. It was very routine, we had the same, our welcome statement every day, and then our check in every day and kind of how everybody’s feeling” - *Anna*    "I definitely felt in all of those pieces of education, we needed more of it, not maybe a whole bunch of more literature, but maybe more discussion.” - *Vera* | “A few times we had to kind of shut it down and move along, but mostly it flowed very naturally, and it ticked every item” - *Ellen*    I think having structure is super valuable, because that came up. … just the acknowledgement that it’s different when it’s just casual getting together. And we feel like there’s been this great relational connection, which there was, but it is helpful, the structure was helpful, and they recognize that for sure. - *Helen*    “We really appreciated the extra educational resources that we got by email after the meeting with [Name], and we used a couple of those, and they were great. They were a little bit more, the tip sheets were a little broader and a little more academic, and what we got from [Name] was a little more tailored to a group meeting.” - *Laura* |
| **Delivery Method** | “I thought they were a great team. And they would kind of kind of pick up from each other. I'm not sure how much preparation they did together. But everything just seemed to be kind of seamless. So, it worked. They worked very well together.” - *Kate*    “I think that while the facilitator, the professional may not have had lived experience per se with what we all had shared in terms of lived experience. But there’s always stuff in life that you can pull from” - *Jane*    “The facilitator was amazing. When people kind of didn't have much to say, she had a way around asking questions to bring out for people. Oh, how did you feel about that? Or would you have done it this way or that way? Because sometimes we're so lost in the stress of being with the addict. I found that she brought a lot of that safety to us too, and how we felt about answering it amongst groups.” - *Jackie*    “Because [Name], she had a lot of good information, lot of good, for lack of a better term, stories to tell. Because life experience, she survived it, and now she’s turned her worst days of her life into something good to help others, you know what I’m saying?” - *Jason* | “I'm a big supporter of having peers in the workplace, and this experience was really great. With [Name] knowledge, the counselling knowledge, and then with me having the experience, it was just, it was perfect.” - *Carrie*    “I think [Name] and I had a really good kind of back and forth. Sometimes she was the one to kind of say, 'OK, let’s move on.’ Sometimes, we supported each other, it was a good partnership, I’d say." - *Ellen* |
| **Group Dynamic** | “I know it can be different for everybody but sometimes it’s nice just to be with sharing with people who can hear you – the good, the bad, whatever, right? Without the judgment. I think that was a big piece.” - *Jane*    “We were all happy to see each other, we give each other a hug when we leave, no they were, every single person had a different, whether it was male or female child or a different experience or a different drug that they're on.” - *Ivy*    “I think there was so much compassion within our group and that I think allowed me to be OK and feel more safe with that, and the material that we were going through and talking about it.”- *Rita*    “Well, and also sharing in the journey of learning new behaviours too and encouraging setting boundaries and you’re not being a bad mom.”- *Serena*    “It was just all positive, everything, information, friends. Just support, because we have, if I had to, I could call anybody or people I have the contacts, and we can talk.” - *Jason*    “It was nice to know that, with ourselves anyway, we didn’t have to hide, we didn’t have to pretend we were somebody else. And I live in a very small community, as you know, I mean there are not many people here…” - *Betty* | “And it was, it seems to be very helpful and very, just provides the space for the people to connect and feel supported. Yeah. And they're not being kind of blamed or stigmatized that there's something wrong with the parents, why their kids are grown up like that or what's wrong, right” - *Nina*    “I was a little surprised at how fast the group cohesiveness and openness to the topic developed. And so like [name] was reporting to me and our supervision of like, no, like they're regular attendees. They're on board. They're pumped.” - *Sam* |
| **Methods** | “And like I say, I was comfortable with questions and I see the validity of them” - *Vera*    “It was good, the forms were simple, so they weren't complicated, they were easy to answer. Me being part of a research, part guinea pig, one, I personally feel honoured, right. I don't know that much about drug addiction, and my daughter has just started this. So, this came up at a perfect opportunity for me, when I was asked to fill out all the forms and everything, it was OK…” - *Nora*    “And then the survey questions I found a little hard to answer, just because, I mean, our son doesn’t live with us. And a lot of the questions pertain to if he was living with us, how we feel and how we deal with everyday life and stuff.” - *Anna* | “And so, that was, that would be something to cover in maybe training, “How do you respond when that happens?” - *Ellen*    "I think that would also feel, the facilities might feel more supported, yeah. I felt like maybe there were lots of assumptions that I would know all that, but I kind of went in feeling like I didn’t know it all and I had to study it." - *Laura*    I” think that when you're doing the training and stuff, just to prepare people for the last session, right, because it was very emotional.” - *Carrie* |
